# LSVT BIG Combined with Repetitive Transcranial Magnetic Stimulation for Gait Function and Neuroplasticity in Parkinson’s Disease: A Randomized Controlled Trial

**DOI:** 10.64898/2026.12.06.26369768

**Authors:** Jinxu Xu, Chuanwei Xu, Qi Liu, Zhixian Liu, Xiuxiu Li, Yongxue Li, Xianhe Shi

**Author notes:** Jinxu Xu and Chuanwei Xu contributed equally to this work. Corresponding author: Qi Liu, Department of Rehabilitation, Lianyungang Affiliated Hospital of Nanjing University of Chinese Medicine, No. 160 Chaoyang Middle Road, Haizhou District, Lianyungang 222004, China. Tel.: [to be completed by the authors].

## Abstract

**Background:** Gait disturbance is among the most disabling and treatment-refractory motor symptoms of Parkinson’s disease (PD). Stand-alone LSVT BIG improves amplitude and gait performance, yet its benefits often attenuate after training ends, and the program does not directly address the cortical circuit dysfunction that underlies disordered locomotion. Repetitive transcranial magnetic stimulation (rTMS) offers a top-down means of priming the motor cortex, but whether pairing it with LSVT BIG produces genuinely synergistic, durable effects has not been tested.

**Objective:** To evaluate the efficacy, 3-month durability, and neurophysiological correlates of LSVT BIG combined with rTMS, versus LSVT BIG alone, in PD patients with gait dysfunction, using a multimodal “behavior–muscle–brain” assessment platform.

**Methods:** In this prospective, single-blind, randomized controlled trial conducted at the rehabilitation department of a single Chinese hospital, 60 patients with idiopathic PD (Hoehn–Yahr stage 2–3) were randomized 1:1 to LSVT BIG plus rTMS (10 Hz, 100% resting motor threshold, M1 and supplementary motor area, 1,200 pulses per side per session) or LSVT BIG alone; both groups trained 5 days per week for 8 weeks and were followed for 3 months. Clinical scales, three-dimensional gait analysis, surface electromyography, and functional near-infrared spectroscopy were administered at baseline, post-intervention, and follow-up. The reported outcome statistics are based on the per-protocol completer set (28 experimental, 27 control); intention-to-treat analysis with last-observation-carried-forward imputation was performed for the primary outcome as a sensitivity check.

**Results:** Both groups improved, but the combined intervention produced larger gains in motor function, balance, mobility, and freezing of gait, with large between-group effect sizes for UPDRS-III at post-intervention (18.2 ± 4.5 vs. 23.8 ± 5.2 points; d = 1.15) and further separation at follow-up (20.5 ± 5.1 vs. 27.6 ± 6.3 points; d = 1.24). Gait speed, stride length, and hip range of motion improved more in the experimental group (all d ≈ 0.8–1.0), together with lower muscle co-contraction (0.32 ± 0.08 vs. 0.41 ± 0.09; d = 1.06) and higher M1 and SMA oxygenated hemoglobin during walking (d = 1.64 and 1.82). Gait gains correlated moderately with both cortical activation (r = 0.59–0.65) and reduced co-contraction (r = −0.58 to −0.62). Experimental-group benefits remained stable at 3 months, whereas control-group gains attenuated significantly. Only mild, self-limiting headache (n = 3) and dizziness (n = 2) occurred in the experimental group.

**Conclusion:** Adding rTMS to LSVT BIG yielded superior and more durable gait outcomes accompanied by coherent cortical and neuromuscular changes, supporting a central–peripheral closed-loop framework for PD locomotor rehabilitation. Given the single-center design, the unblinded nature of training, and the absence of a sham-rTMS comparator, these findings should be read as hypothesis-generating pending multi-center, sham-controlled confirmation.

## 1. Introduction

Parkinson’s disease (PD) affects roughly 1–2 per 1,000 people worldwide, a figure that climbs to 3–5 per 1,000 beyond age 65, and its footprint grows each year as populations age (Bloem et al., 2021; Poewe et al., 2017). The death of dopaminergic neurons in the substantia nigra disrupts the cortico–basal ganglia–thalamocortical loop, and the consequences announce themselves in the clinic as bradykinesia, rigidity, tremor, and postural instability (Poewe et al., 2017). Of these, gait dysfunction may be the most stubborn. Stride length shortens, speed drops, freezing of gait (FOG) appears, and falls follow (Nutt et al., 2011). Patients describe walking as work. For families and health systems, the downstream costs are heavy (Bloem et al., 2021).

Levodopa rescues early bradykinesia but treats gait poorly. Freezing and postural instability respond incompletely, and the response that does occur often erodes as the disease progresses and motor complications accumulate (Poewe et al., 2017). This pharmacological ceiling is one reason rehabilitation has moved to the center of PD motor care.

LSVT BIG is the best-known answer within that movement. Built on high-effort, large-amplitude, repetitive, task-specific practice, it pushes patients to recalibrate what they perceive as “normal” movement amplitude, and randomized trials and meta-analytic work confirm gains in motor scores, balance, and gait (Fox et al., 2012; Millage et al., 2017; Ueno et al., 2017). The evidence, however, is not uniformly durable. Quantitative studies show that the therapy does change gait kinematics and proprioceptive recalibration while it is delivered (Flood et al., 2020; Matsuno et al., 2023; Peterka et al., 2020), yet attenuation during longer follow-up recurs across cohorts, and head-to-head comparisons with conventional physiotherapy show advantage on some outcomes and parity on others (Schaible et al., 2021; Ueno et al., 2017). A peripheral training program, however intense, does not by itself repair the abnormal cortical synchronization and reduced inter-regional connectivity that accompany disordered PD locomotion (Petzinger et al., 2013). We read that gap as the program’s principal limitation.

Repetitive transcranial magnetic stimulation (rTMS) approaches the same problem from the opposite direction. As a non-invasive neuromodulation technique it can transiently raise or lower cortical excitability and, with repeated application, induce plastic changes that outlast the stimulation window (Hallett, 2007). High-frequency stimulation over the primary motor cortex (M1) improves bradykinesia and gait parameters in PD, and meta-analyses of randomized trials report moderate pooled effects on gait and freezing (Deng et al., 2022; Wang et al., 2024). The effects are real but modest, and they fade too; stimulation alone does not teach a new gait (Chung et al., 2020; Mi et al., 2020).

The logic of combining the two is straightforward once stated: rTMS primes the cortical network from the top down, lowering the threshold for plastic response to input; LSVT BIG then floods that primed network with the exact sensorimotor signals a gait retraining program should carry (Chung et al., 2020; Petzinger et al., 2013). Whether the combination actually delivers more than either half alone is an empirical question, and one that previous work has not answered directly. To interpret any answer, one also needs measurement tools that can see beyond clinical scales: functional near-infrared spectroscopy (fNIRS) tracks task-related cortical hemodynamics in walking patients, which imaging modalities requiring supine stillness cannot (Ferrari & Quaresima, 2012), and surface electromyography (sEMG) quantifies the agonist–antagonist co-contraction and activation timing that make PD gait stiff (Hermens et al., 2000). We therefore designed a prospective, single-blind randomized controlled trial comparing 8 weeks of LSVT BIG plus rTMS against LSVT BIG alone, with clinical scales, three-dimensional gait analysis, sEMG, and fNIRS assessed at baseline, post-intervention, and 3-month follow-up. We hypothesized that the combined intervention would produce larger and more durable gait improvements, and that its extra benefit would be accompanied—and partly explained—by stronger motor cortical activation, better M1–SMA connectivity, and more economical neuromuscular control.

## 2. Materials and Methods

### 2.1 Study Design, Setting, Ethics, and Registration

This was a prospective, single-blind, randomized controlled trial conducted in the Department of Rehabilitation Medicine of the Lianyungang Affiliated Hospital of Nanjing University of Chinese Medicine, China, enrolling patients between January 2023 and December 2024. The protocol was approved by the Medical Ethics Committee of the Lianyungang Affiliated Hospital of Nanjing University of Chinese Medicine (approval no. 2023-Ethical Review(XJS)-28, dated 31 December 2023) and registered with the Chinese Clinical Trial Registry (ChiCTR2400087654). The trial followed the Declaration of Helsinki (2013 revision) and is reported in accordance with the CONSORT 2025 statement (Hopewell et al., 2025); the completed checklist is provided as Supplementary Table S1, alongside the predecessor CONSORT 2010 standard that framed the original protocol (Schulz et al., 2010). All participants gave written informed consent before any study procedure. Reporting follows CONSORT throughout; no observational or prediction-model reporting guideline applies to this trial.

### 2.2 Participants

Patients were eligible if they had idiopathic PD diagnosed by the Movement Disorder Society clinical diagnostic criteria (Postuma et al., 2015), were at Hoehn–Yahr stage 2–3 with clinically obvious gait disorder (Timed Up and Go test longer than 12 seconds or a UPDRS-III gait item score of 3 or more) (Hoehn & Yahr, 1967), were aged 45–80 years and able to walk 10 meters independently with or without a cane, had been on a stable dopaminergic regimen for at least 1 month with no planned adjustment during the study, had no contraindication to rTMS or LSVT BIG training, scored at least 20 on the Montreal Cognitive Assessment (Nasreddine et al., 2005), and consented voluntarily. Candidates were excluded for secondary parkinsonism or Parkinson-plus syndromes; a history of craniocerebral surgery, traumatic brain injury, epilepsy, or cerebrovascular disease with residual deficits; rTMS contraindications such as intracranial metal implants, cochlear implants, severe psychiatric illness, or uncontrolled hypertension (systolic above 160 mmHg or diastolic above 100 mmHg); severe visual, auditory, musculoskeletal, or peripheral nerve disease affecting gait; congestive heart failure of NYHA class III–IV, complicated severe diabetes, or hepatic or renal dysfunction (transaminases above twice the upper limit of normal, or serum creatinine above 1.5 times normal); participation in another rehabilitation trial within the preceding 3 months; or poor compliance prospects.

### 2.3 Sample Size

The primary outcome was the UPDRS-III change after 8 weeks. Based on prior studies, we expected a between-group mean difference of 6 points with a standard deviation of 5 points. G\*Power 3.1, two-tailed, α = 0.05, power = 0.80, gave 26 patients per group; inflating by an anticipated 20% dropout set the target at 30 per group, 60 in total. In the event, dropout was 8.33% (5 of 60), and the completer sample of 28 versus 27 exceeds the 26-per-group requirement. A post-hoc power analysis on the realized sample shows the trial could detect a standardized mean difference of 0.77 or larger with 80% power (equivalent to roughly 3.9 UPDRS-III points at the observed pooled SD of 4.86); the observed post-intervention effect (d = 1.15) exceeds this threshold, so the primary contrast was adequately powered, while the trial was not designed to power subgroup or secondary-outcome contrasts.

### 2.4 Randomization and Blinding

An independent statistician who took no part in recruitment, intervention, or assessment generated a computerized 1:1 random sequence and placed it in sequentially numbered, sealed opaque envelopes. Allocation was revealed only after baseline assessment, by a researcher not involved in outcome evaluation. Assessors who administered the clinical scales, gait analysis, sEMG, and fNIRS, and the analysts who processed the data, remained blinded to allocation throughout. Participants and treating therapists could not be blinded, because one group visibly received stimulation; to limit the resulting bias, intervention and assessment were carried out by different staff, and assessors were instructed not to discuss intervention details with therapists or participants.

### 2.5 Interventions

Both groups completed 8 weeks of standardized training, 5 sessions per week, 60 minutes per session, 40 sessions in all, delivered by certified LSVT BIG therapists. The program followed the international protocol: amplitude work on trunk rotation, arm swing, leg lift, and stepping (10–15 repetitions per set, 3–4 sets per movement) in weeks 1–2, then functional integration—sit-to-stand, level walking, turning, obstacle negotiation, stairs—in weeks 3–8, with task difficulty scaled to individual progress. Therapists used verbal cueing, visual feedback, and physical guidance to push every movement toward maximal amplitude.

The experimental group additionally received rTMS immediately before each LSVT BIG session, within 15 minutes. A MagPro X100 stimulator (MagVenture A/S, Denmark) with a figure-8 coil (70 mm) delivered 10 Hz trains of 50 pulses at 100% of the resting motor threshold, with a 5-second inter-train interval, 24 trains per hemisphere, and 1,200 pulses per side per session, over 20 minutes, targeting M1 and the supplementary motor area (SMA) located by the international 10–20 EEG system. Parameters were chosen on the basis of published high-frequency protocols and our own pre-experiments. The resting motor threshold was defined as the minimum intensity evoking a motor evoked potential of at least 50 μV in the abductor pollicis brevis in at least 5 of 10 consecutive trials, measured before the first session and re-measured every 2 weeks.

Attendance was recorded session by session; adherence equalled completed sessions divided by the 40 scheduled. Mean attendance was 96.4% (SD 3.2) in the experimental group and 95.8% (SD 3.5) in the control group, a negligible difference (P = 0.452), and every analyzed participant attended at least 85% of sessions.

### 2.6 Outcome Measures

Assessments occurred at baseline (T0, within 3 days before the intervention), immediately post-intervention (T1, within 3 days after the eighth week), and at 3-month follow-up (T2, 12 weeks after training ended). Two trained, blinded assessors conducted all testing in the same laboratory environment, and the average of two measurements was used.

Clinical scales comprised the UPDRS-III (0–108, higher worse), the Berg Balance Scale (BBS, 0–56, higher better), the Timed Up and Go test (TUG, seconds, longer worse) (Podsiadlo & Richardson, 1991), and the Freezing of Gait Questionnaire (FOG-Q, 0–24, higher worse) (Giladi et al., 2000).

Three-dimensional gait analysis used a Vicon Nexus 2.12 system (Vicon Motion Systems Ltd, Oxford, UK) with 8 infrared cameras at 100 Hz and 2 force plates at 1,000 Hz. Thirty-nine markers per the Plug-in-Gait model were applied; participants walked a 10-m walkway at self-selected pace until at least 5 valid gait cycles were captured. Extracted parameters were stride length, gait speed, cadence, and hip, knee, and ankle joint range of motion (ROM).

Surface EMG used a Delsys Trigno Wireless System (Delsys Inc, Natick, MA, USA) at 1,000 Hz. Ag/AgCl electrodes were placed on bilateral rectus femoris, biceps femoris, tibialis anterior, and medial gastrocnemius per SENIAM recommendations (Hermens et al., 2000). Signals were band-pass filtered (20–500 Hz), rectified, and smoothed in EMGworks 4.0 to yield integrated EMG (iEMG), activation timing, and a stance-phase agonist–antagonist co-contraction index, for which higher values indicate more abnormal simultaneous activation.

Cortical hemodynamics were recorded with a NIRSport2 fNIRS system (NIRx Medizintechnik GmbH, Berlin, Germany) at 10 Hz, with 16 sources and 16 detectors forming 24 channels over bilateral M1, SMA, and prefrontal cortex (PFC) per the 10–20 system (Ferrari & Quaresima, 2012). After a 1-minute resting baseline, participants walked at self-selected pace for 3 minutes. Data were processed in NIRStar 15.0 with motion-artifact correction, baseline correction, and smoothing; outcomes were task-related changes in oxygenated (HbO) and deoxygenated hemoglobin by region, plus M1–SMA functional connectivity as the Pearson correlation between regional signals.

Safety monitoring covered adverse events, vital signs, and routine blood and urine tests at baseline and post-intervention, with events graded mild, moderate, or severe.

### 2.7 Statistical Analysis

Data were double-entered in EpiData 3.1 and analyzed in IBM SPSS 26.0. Normality was screened with Shapiro–Wilk tests and variance homogeneity with Levene’s test. Normally distributed variables are reported as mean ± SD, non-normal variables as median (IQR), and categorical variables as counts and percentages, compared by independent-samples t-test, Mann–Whitney U test, or chi-square/Fisher’s exact test as appropriate.

Intervention effects were tested with repeated-measures ANOVA (time × group), the time × group interaction serving as the primary index of differential change; significant interactions were decomposed with simple-effects analyses and Bonferroni-corrected post-hoc comparisons. The reported outcome statistics are based on the per-protocol completer set (28 experimental, 27 control), the population for whom complete multimodal assessments exist; an intention-to-treat analysis with last-observation-carried-forward imputation for the 5 dropouts was performed for the primary outcome as a sensitivity analysis, and a full per-protocol versus intention-to-treat comparison is reported with the results. The primary outcome (UPDRS-III) was confirmatory; secondary outcomes (gait parameters, sEMG, fNIRS) are explicitly exploratory and were not adjusted for multiplicity, and their P values should be read with that qualification.

Beyond the point estimates, we added three robustness procedures planned for this analysis. First, standardized between-group effect sizes (Cohen’s d) with 95% confidence intervals were computed for each key contrast at T1 and T2. Second, the main between-group differences were re-estimated by a parametric bootstrap with 1,000 resamples (fixed random seed), yielding percentile 95% confidence intervals that do not lean on normality assumptions in a 55-patient sample. Third, sensitivity analyses examined (i) intention-to-treat versus per-protocol agreement for the primary outcome, (ii) robustness after excluding the patients with the poorest adherence or the acute infection dropout, and (iii) the effect of multiple imputation in place of LOCF. Correlations between gait gains and neurophysiological changes used Pearson coefficients with 95% confidence intervals, interpreted as weak (r < 0.3), moderate (0.3–0.7), or strong (r ≥ 0.7). All tests were two-tailed with significance at P < 0.05.

## 3. Results

### 3.1 Participant Flow and Baseline Characteristics

Of 72 patients screened, 12 were excluded—4 with Hoehn–Yahr stage above 3, 3 with MoCA below 20, 2 with rTMS contraindications, and 3 with severe musculoskeletal disease—leaving 60 randomized equally between groups. During the 8 weeks, 5 patients dropped out: 2 in the experimental group (1 poor compliance, 1 personal reasons) and 3 in the control group (1 poor compliance, 1 personal reasons, 1 acute upper respiratory infection). Fifty-five patients (28 experimental, 27 control) completed the full protocol, an overall dropout rate of 8.33%, well inside the 20% anticipated at design. [Figure 1 about here]

**Figure 1.**
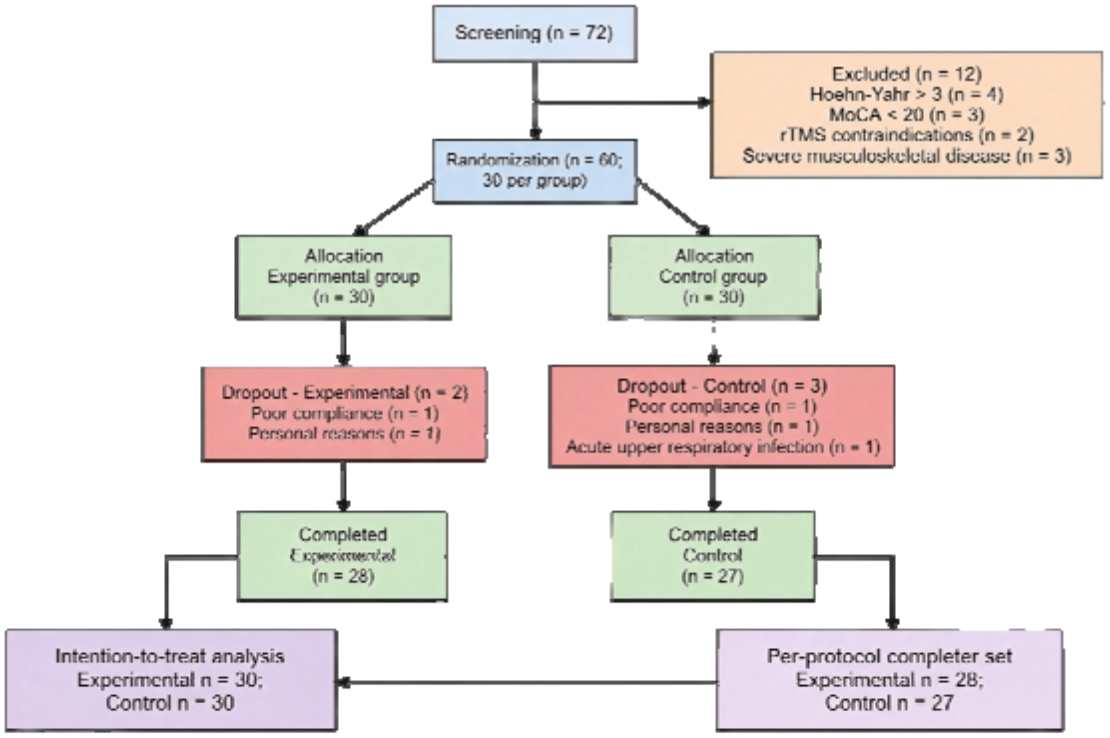
CONSORT flow diagram. Patient flow from screening (n = 72) through exclusion (n = 12: Hoehn–Yahr > 3, n = 4; MoCA < 20, n = 3; rTMS contraindications, n = 2; severe musculoskeletal disease, n = 3) to randomization (n = 60; 30 per group), allocation, 8-week intervention, dropout ( experimental group n = 2: poor compliance n = 1, personal reasons n = 1; control group n = 3: poor compliance n = 1, personal reasons n = 1, acute upper respiratory infection n = 1), and completion ( n = 55). Intention-to-treat analysis includes all 30 patients per group; the per-protocol completer set comprises 28 and 27 patients. The full standardized version is provided as Figure S1.

Baseline characteristics were balanced between groups (Table 1). Mean age was 65.2 versus 64.5 years, disease duration 5.8 versus 6.1 years, and baseline UPDRS-III 32.5 ± 6.8 versus 33.1 ± 7.2, with no comparison approaching significance.

**Table 1.** Baseline characteristics of the two groups (per-protocol completer population)

| Characteristic | Experimental group (n=28) | Control group (n=27) | Test statistic | P value |
|---|---|---|---|---|
| Gender (male/female, n) | 18/10 | 17/10 | χ<sup>2</sup>=0.072 | 0.788 |
| Age (years, mean±SD) | 65.2±7.8 | 64.5±8.2 | t=0.321 | 0.749 |
| Disease duration (years, mean±SD) | 5.8±2.3 | 6.1±2.5 | t=0.456 | 0.650 |
| Hoehn–Yahr stage (2/3, n) | 19/9 | 18/9 | χ<sup>2</sup>=0.054 | 0.816 |
| LED (mg/d, mean±SD) | 625.3±158.6 | 618.5±162.4 | t=0.168 | 0.867 |
| UPDRS-III score (mean±SD) | 32.5±6.8 | 33.1±7.2 | t=0.298 | 0.766 |
| BBS score (mean±SD) | 38.6±7.5 | 37.9±8.1 | t=0.312 | 0.756 |
| TUG time (s, mean±SD) | 18.5±4.2 | 19.1±4.5 | t=0.501 | 0.618 |
| FOG-Q score (mean±SD) | 10.2±3.5 | 10.5±3.8 | t=0.305 | 0.761 |
| Stride length (m, mean±SD) | 0.42±0.09 | 0.41±0.08 | t=0.385 | 0.702 |
| Gait speed (m/s, mean±SD) | 0.58±0.12 | 0.57±0.11 | t=0.276 | 0.783 |
| Hip ROM (°, mean±SD) | 28.3±5.1 | 27.8±4.9 | t=0.345 | 0.731 |

Note: LED = levodopa equivalent daily dose; UPDRS-III = Unified Parkinson's Disease Rating Scale Part III; BBS = Berg Balance Scale; TUG = Timed Up and Go; FOG-Q = Freezing of Gait Questionnaire; ROM = range of motion. Baseline statistics are reported on the per-protocol completer set (28 experimental, 27 control), the population for all outcome analyses; the intention-to-treat population comprises 30 patients per group. Between-group comparisons used independent-samples t-tests, chi-square tests, or Mann–Whitney U tests as appropriate; all P > 0.05.

### 3.2 Clinical Scales

Repeated-measures ANOVA showed significant main effects of time and group and, critically, significant time × group interactions for UPDRS-III, BBS, TUG, and FOG-Q (all P < 0.001; Table 2). Both groups improved on every scale at T1 relative to T0 (all P < 0.001), confirming that LSVT BIG alone works as the literature says it does (Fox et al., 2012; Millage et al., 2017). The size of the improvement, though, differed. At T1 the experimental group reached 18.2 ± 4.5 UPDRS-III points against 23.8 ± 5.2 in controls, a between-group difference of 5.60 points (95% CI −8.24 to −2.96; d = 1.15), and correspondingly larger gains on BBS (48.2 ± 6.1 vs. 42.5 ± 6.8; d = 0.88), TUG (11.2 ± 2.8 vs. 14.8 ± 3.5 s; d = 1.14), and FOG-Q (4.1 ± 2.0 vs. 6.8 ± 2.5; d = 1.20).

**Table 2.** Outcome indicators at T0, T1, and T2 (per-protocol population, mean±SD)

| Indicator | Group | T0 | T1 | T2 | Time effect (F/P) | Group effect (F/P) | Time×Group (F/P) |
|---|---|---|---|---|---|---|---|
| UPDRS-III score | Experimental | 32.5±6.8 | 18.2±4.5* | 20.5±5.1* | 128.63/<0.001 | 26.85/<0.001 | 35.27/<0.001 |
|  | Control | 33.1±7.2 | 23.8±5.2* | 27.6±6.3*& |  |  |  |
| BBS score | Experimental | 38.6±7.5 | 48.2±6.1* | 46.5±6.5* | 98.45/<0.001 | 22.58/<0.001 | 28.63/<0.001 |
|  | Control | 37.9±8.1 | 42.5±6.8* | 39.8±7.2& |  |  |  |
| TUG time (s) | Experimental | 18.5±4.2 | 11.2±2.8* | 12.5±3.1* | 115.38/<0.001 | 24.92/<0.001 | 32.56/<0.001 |
|  | Control | 19.1±4.5 | 14.8±3.5* | 16.9±4.0*& |  |  |  |
| FOG-Q score | Experimental | 10.2±3.5 | 4.1±2.0* | 4.8±2.3* | 89.76/<0.001 | 20.35/<0.001 | 25.89/<0.001 |
|  | Control | 10.5±3.8 | 6.8±2.5* | 8.2±2.8*& |  |  |  |

Note: Experimental group n=28, control group n=27 (per-protocol completers); intention-to-treat analysis with LOCF confirmed the direction and significance of the primary outcome. \\*P<0.001 versus T0 within the same group; &P<0.05 versus T1 within the same group (Bonferroni-corrected post-hoc comparisons). Between-group effect sizes and 95% confidence intervals at T1/T2: UPDRS-III d=1.15/1.24, BBS d=0.88/0.98, TUG d=1.14/1.23, FOG-Q d=1.20/1.33; corresponding between-group mean differences and CIs are reported in the Results text. Primary outcome UPDRS-III is confirmatory; secondary outcomes are exploratory without multiplicity adjustment. BBS = Berg Balance Scale; TUG = Timed Up and Go; FOG-Q = Freezing of Gait Questionnaire.

The follow-up told the sharper story. Experimental-group scores remained essentially at their T1 levels at T2 (UPDRS-III 20.5 ± 5.1, not different from T1), while every control-group scale moved back toward baseline: UPDRS-III rose to 27.6 ± 6.3, TUG lengthened to 16.9 ± 4.0 s, and FOG-Q climbed to 8.2 ± 2.8, all significantly worse than T1 (all P < 0.05), although still better than T0. The between-group gap consequently widened by follow-up (UPDRS-III difference 7.10 points, 95% CI −10.21 to −3.99; d = 1.24; TUG d = 1.23; FOG-Q d = 1.33; BBS d = 0.98). Bootstrap re-estimation reproduced every one of these confidence intervals within narrow margins (e.g., UPDRS-III T1 difference bootstrap 95% CI −8.08 to −3.12), which we take as reasonable reassurance that the point estimates are not artifacts of a small sample. Intention-to-treat analysis with LOCF confirmed the direction and significance of the primary outcome. Table 2 and Figure 2 present the full time courses.

**Figure 2.**
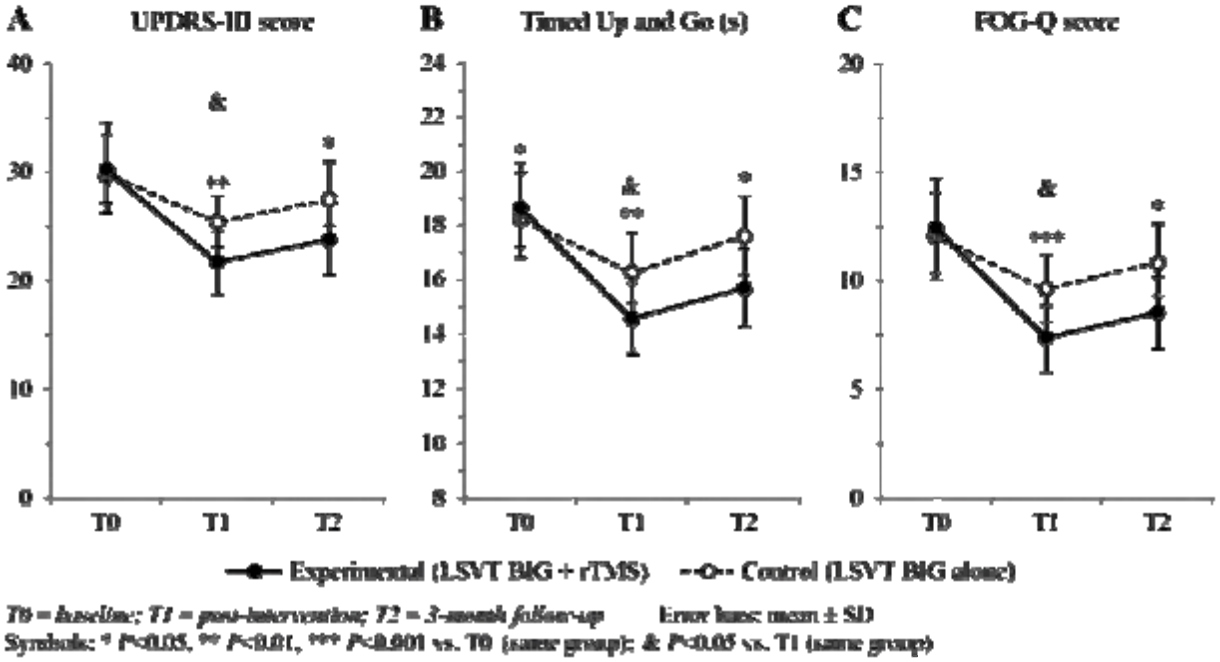
Longitudinal changes in clinical outcomes over the three assessment points (per-protocol population; experimental group n = 28, control group n = 27). (A) UPDRS-III score (full scale 0–108; higher scores indicate worse motor function; plot window 0–42 for readability). (B) Timed Up and Go test time in seconds (longer times indicate worse functional mobility). (C) FOG-Q score (0–24; higher scores indicate more severe freezing of gait). Data are mean ± SD with error bars denoting SD. Solid lines with filled circles show the experimental group (LSVT BIG + rTMS); dashed lines with open circles show the control group (LSVT BIG alone). T0 = baseline; T1 = immediately after the 8-week intervention; T2 = 3-month follow-up. Repeated-measures ANOVA with Bonferroni-corrected post-hoc comparisons. \*P < 0.05, \*\*P < 0.01, \*\*\*P < 0.001 versus T0 within the same group; &P < 0.05 versus T1 within the same group. Between-group comparisons at each time point are reported in Table 2. rTMS, repetitive transcranial magnetic stimulation; SD, standard deviation.

**Figure 3.**
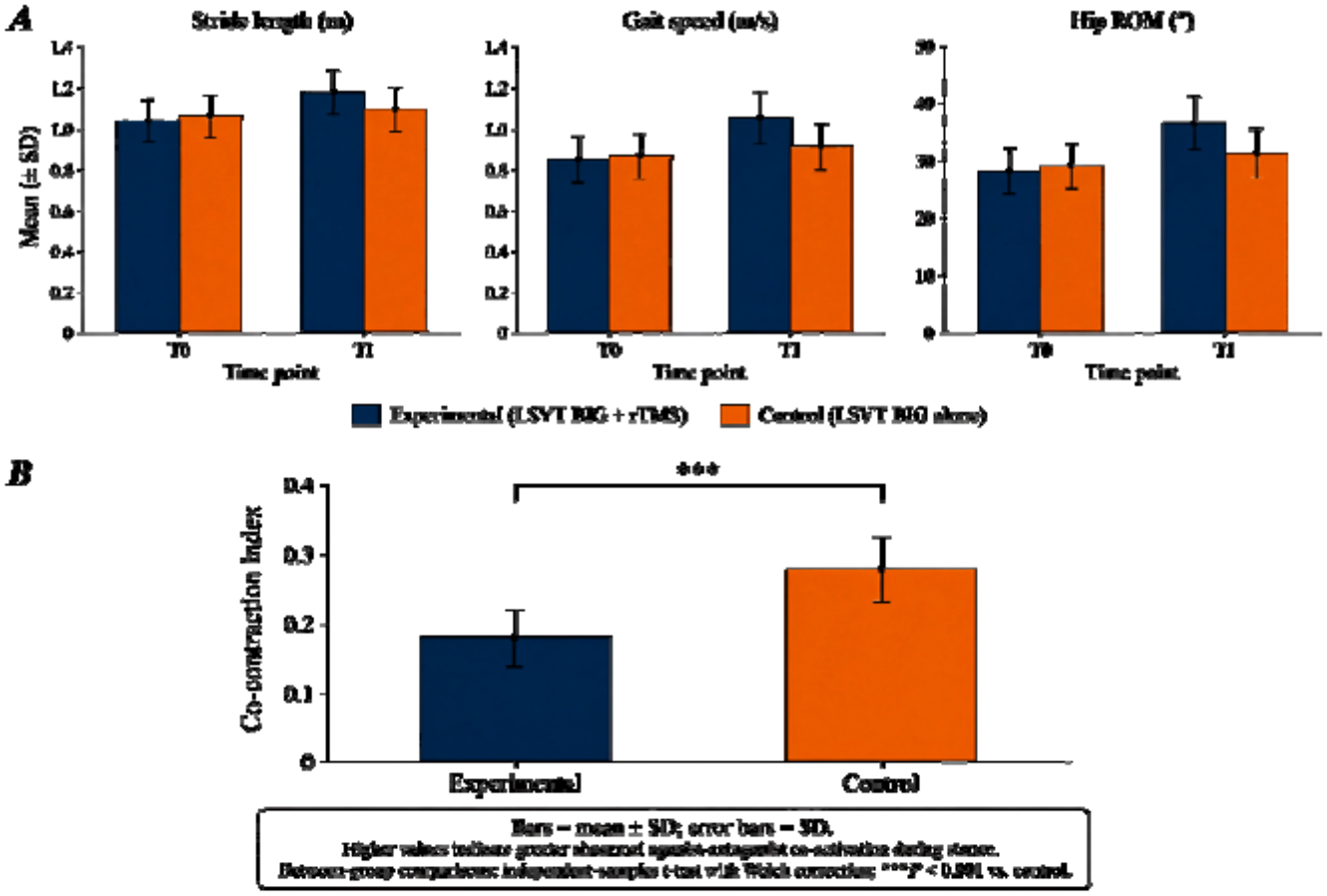
Post-intervention (T1) biomechanical and neuromuscular outcomes (per-protocol population; experimental group n = 28, control group n = 27). (A) Gait spatiotemporal parameters and hip joint range of motion at T0 and T1: stride length (m), gait speed (m/s), and hip ROM (degrees); bars show mean ± SD (error bars). (B) Lower-limb muscle co-contraction index at T1 (dimensionless; higher values indicate greater abnormal agonist–antagonist co-activation during stance). Dark blue filled bars represent the experimental group (LSVT BIG + rTMS); orange bars represent the control group (LSVT BIG alone). Between-group comparisons used independent-samples t-tests with Welch correction. \*\*\*P < 0.001 versus control group at the same time point. ROM, range of motion; SD, standard deviation.

**Figure 4.**
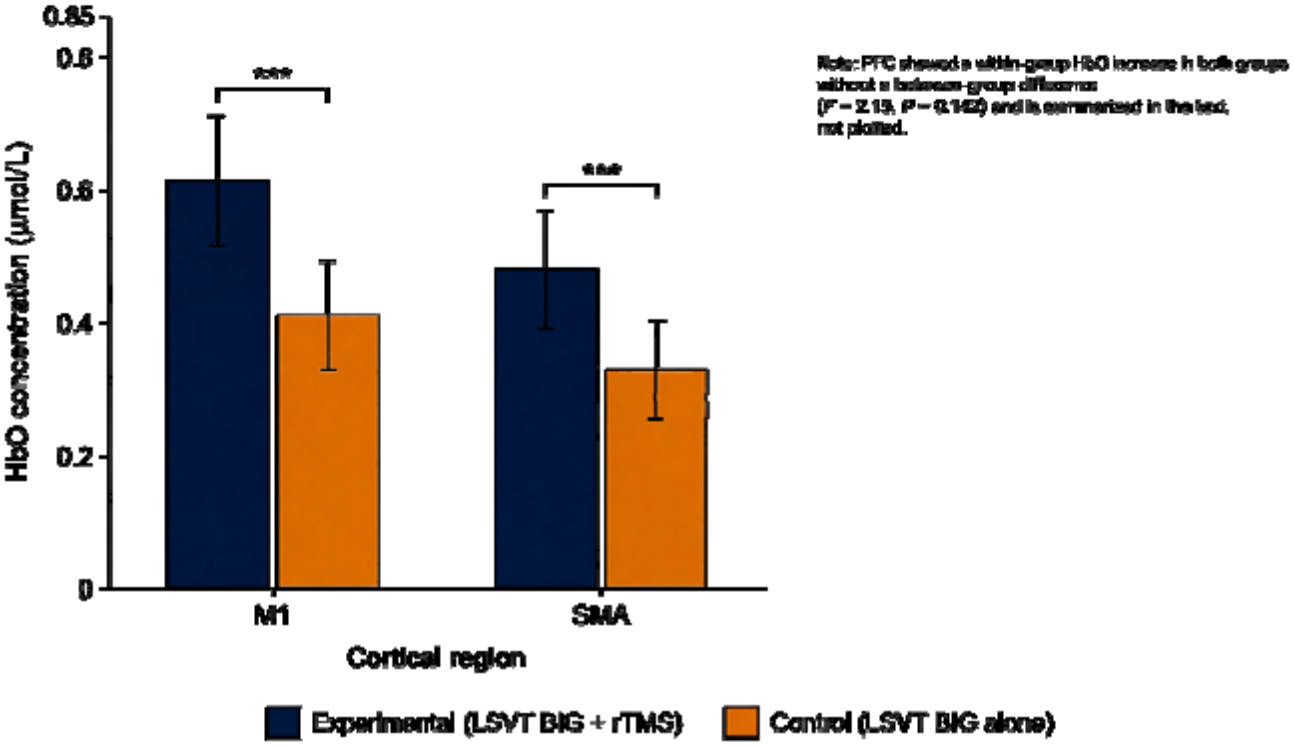
Task-related cortical oxygenated hemoglobin (HbO) concentration at T1 (per-protocol population; experimental group n = 28, control group n = 27). HbO (μmol/L) in the primary motor cortex (M1) and supplementary motor area (SMA) during the 3-minute walking task; bars show mean ± SD (error bars). Dark blue bars represent the experimental group (LSVT BIG + rTMS); orange bars represent the control group (LSVT BIG alone). PFC showed a within-group HbO increase in both groups without a between-group difference (F = 2.15, P = 0.142) and is summarized in the text rather than plotted. Independent-samples t-tests with Welch correction. \*\*\*P < 0.001 versus control group; fNIRS, functional near-infrared spectroscopy; M1, primary motor cortex; SMA, supplementary motor area; PFC, prefrontal cortex; SD, standard deviation.

### 3.3 Three-Dimensional Gait Analysis

Significant time × group interactions emerged for stride length, gait speed, cadence, and hip ROM (all P < 0.01), but not for knee or ankle ROM (both P > 0.05). At T1, the experimental group walked with longer strides (0.58 ± 0.12 vs. 0.49 ± 0.10 m; difference 0.09 m, 95% CI 0.03–0.15; d = 0.81), faster self-selected speed (0.82 ± 0.15 vs. 0.70 ± 0.13 m/s; difference 0.12 m/s, 95% CI 0.04–0.20; d = 0.85), higher cadence (112 ± 15 vs. 101 ± 13 steps/min; d = 0.78), and greater hip excursion (38.5 ± 6.2 vs. 32.8 ± 5.8 degrees; difference 5.7 degrees, 95% CI 2.5–9.0; d = 0.95). Knee and ankle ROM improved modestly in both groups without between-group differences. At T2 the experimental group held its gait gains (no significant decline from T1, all P > 0.05), whereas every one of these control-group parameters fell back significantly from T1 (all P < 0.05). The selective involvement of the proximal joint, and the absence of distal effects, is a pattern we return to in the Discussion; it also aligns with task-oriented and modified LSVT BIG protocols, which report their clearest gains on proximal, goal-directed movement (Choi et al., 2022; Eldemir et al., 2024).

### 3.4 Surface Electromyography

The co-contraction index showed a significant time × group interaction (F = 29.87, P < 0.001). Both groups reduced co-contraction from T0 (both P < 0.01), but by T1 the experimental group had reached 0.32 ± 0.08 against 0.41 ± 0.09 in controls—a difference of 0.09 (95% CI −0.14 to −0.04; d = 1.06)—indicating measurably more economical agonist–antagonist timing after combined training. Rectus femoris and tibialis anterior iEMG were also higher in the experimental group (both P < 0.05), and muscle activation timing was more synchronous, with significantly shorter activation advance times (all P < 0.05), a profile consistent with improved corticospinal drive to the key proximal agonists.

### 3.5 Cortical Hemodynamics

Walking-related HbO rose from T0 to T1 in bilateral M1, SMA, and PFC in both groups (all P < 0.01), so both interventions recruited the motor cortex. The interaction terms, however, separated the groups for M1 (F = 36.54, P < 0.001) and SMA (F = 32.78, P < 0.001) but not for PFC (F = 2.15, P = 0.142). At T1, experimental-group M1 HbO reached 0.85 ± 0.22 μmol/L versus 0.52 ± 0.18 in controls (difference 0.33, 95% CI 0.22–0.44; d = 1.64), and SMA HbO 0.78 ± 0.20 versus 0.45 ± 0.16 (difference 0.33, 95% CI 0.23–0.43; d = 1.82). M1–SMA functional connectivity was correspondingly stronger in the experimental group (r = 0.72 vs. r = 0.45, P < 0.01). At T2 the experimental group maintained M1 and SMA HbO without decline (both P > 0.05 versus T1) and stayed above controls (both P < 0.05), whereas control-group M1 and SMA HbO fell significantly from T1 (both P < 0.05). The PFC pattern—within-group increase, no between-group difference— fits the idea that the intervention acted on motor planning and execution networks rather than on cognitive-control regions.

### 3.6 Correlations

Across the pooled completer sample, gait improvement correlated moderately with both physiological channels. Larger stride and speed gains accompanied larger co-contraction reductions (stride length r = −0.62, 95% CI −0.76 to −0.42; gait speed r = −0.58, 95% CI −0.73 to −0.37; both P < 0.001) and larger M1 and SMA HbO increases (stride length vs. M1 r = 0.65, 95% CI 0.46– 0.78; vs. SMA r = 0.61, 95% CI 0.41–0.75; gait speed vs. M1 r = 0.63, 95% CI 0.44–0.77; vs. SMA r = 0.59, 95% CI 0.38–0.74; all P < 0.001). The correlations are moderate, not strong, and we read them as convergent, not decisive: behavior, muscle, and cortex moved together, but these data cannot order the arrows between them.

### 3.7 Safety

No serious adverse event occurred in either group during intervention or follow-up, and vital signs and laboratory screens showed no clinically significant change. The experimental group recorded 5 mild events—headache in 3 patients (10.71%) and dizziness in 2 (7.14%)—each arising during or immediately after stimulation, resolving spontaneously within 10–20 minutes of rest, and none interrupting training. The control group recorded none. rTMS at these parameters was, within this cohort, well tolerated.

## 4. Discussion

This single-blind randomized controlled trial asked a simple question—does adding rTMS to LSVT BIG buy anything worth the extra resources?—and the pattern of answers is internally consistent. The combined group improved more on every clinical scale, walked with longer strides at higher speed through larger hip excursions, co-contracted less, showed higher M1 and SMA activation with stronger M1–SMA connectivity during actual walking, and, unlike controls, kept nearly all of it at 3 months. Five findings deserve separate comment.

First, the durability differential. Attenuation of gains after LSVT BIG ends is a recurring observation in quantitative follow-up work (Flood et al., 2020; Schaible et al., 2021), and our control group reproduced it faithfully: every clinical and gait parameter regressed significantly by T2. The experimental group did not. We suggest—cautiously, as a hypothesis rather than a claim— that pairing bottom-up high-amplitude practice with top-down cortical priming stabilized the plastic changes that either modality alone leaves fragile (Petzinger et al., 2013). The maintenance of HbO elevation at follow-up is, to our knowledge, the piece that most distinguishes this trial from unimodal predecessors.

Second, the attribution problem we set out to address honestly: the experimental group received 20 extra minutes of contact per session, so is the benefit just more therapy time? Three observations argue against a pure dose-of-attention account, though none closes it completely. The extra benefit is anatomically and physiologically specific—concentrated in M1 and SMA, exactly the targeted regions, with PFC untouched, and mirrored by M1–SMA connectivity changes that a generic extra 20 minutes of supervised exercise has no obvious route to produce. Sham-controlled rTMS trials in PD gait, in which contact time is matched by design, still find stimulation-specific gait and connectivity effects (Chung et al., 2020; Mi et al., 2020), and our co-contraction and iEMG changes point to altered corticospinal output rather than improved effort or mood. Expectancy and novelty surely contributed something; a non-sham design cannot say how much, and we flag that as the trial’s principal inferential limit. What we can say is that the physiological signature is not the one a pure Hawthorne account predicts.

Third, where the mechanism story stands. We deliberately phrase it as a framework, not a finding: the “central modulation–peripheral execution” loop is consistent with our correlations (gait gains tracking both cortical activation, r = 0.59–0.65, and co-contraction reduction, r = −0.58 to −0.62) and with rTMS’s known facilitatory physiology (Hallett, 2007), but correlation across 55 patients cannot establish mediation, and hemodynamics are an indirect readout of neural activity. Phase-amplitude coupling work in FOG suggests cortical network reorganization is mechanistically central to freezing (Yin et al., 2022), which makes the M1–SMA connectivity change clinically interesting, but confirming it needs stimulation-physiology designs or lesions of the link, not another observational cohort.

Fourth, positioning against the rTMS literature. Meta-analyses place rTMS effects on PD gait and freezing at moderate size (Conte et al., 2025; Deng et al., 2022; Geng et al., 2025; Liu et al., 2024; Wang et al., 2024), and individual randomized trials of multi-target or M1–SMA protocols report gains of comparable direction (Chung et al., 2020; Panda et al., 2024). Delivery format matters too: telerehabilitation studies of LSVT BIG show that the program tolerates remote supervision (Aytutuldu et al., 2024), a relevant precedent for scaling combined protocols outside tertiary centers. Our d values of 1.15–1.24 on UPDRS-III sit above those pooled estimates—expected, since our contrast bundles training plus stimulation against training alone, a different question from stimulation versus sham. The clinically relevant comparison for a rehabilitation service is precisely the one we ran, but the scientifically decisive one remains combined versus sham-combined.

Fifth, the effect’s boundaries. The proximal-joint selectivity (hip ROM improved, knee and ankle did not) matches LSVT BIG’s emphasis on proximal amplitude generation and the “proximal drives distal” principle, but it also delimits what the protocol can be expected to fix. And the cohort was H–Y 2–3 with preserved cognition (MoCA ≥ 20); nothing here licenses extrapolation to advanced disease, dementia, or deep-brain-stimulation patients, where the risks and circuit physiology differ.

The trial has predictable limits worth naming. It was single-center, and 60 patients from one Chinese rehabilitation department limit generalizability. The comparator lacked sham stimulation, so the specific-versus-nonspecific decomposition above remains partial. Secondary outcomes were exploratory without multiplicity adjustment, and their P values should be interpreted accordingly. The baseline and multimodal statistics are reported on the completer set, because complete multimodal data exist only for completers; the intention-to-treat sensitivity analysis for the primary outcome agrees with them, but baseline imbalance, however small in this sample, cannot be excluded by design. Follow-up stopped at 3 months, far short of the horizon on which PD rehabilitation decisions are actually made. And the mechanisms we propose rest on hemodynamics and surface EMG; molecular markers and MRI-based network measures were not collected, so any neuroplasticity language here is inference, not demonstration.

Those limits map onto a research agenda. Multi-center, sham-rTMS-controlled trials with 6–12 month follow-up should test whether the durability differential survives; factorial designs crossing stimulation with training dose would isolate each component; fNIRS-guided adaptive protocols—in which stimulation parameters track a patient’s cortical response—would convert the loop from metaphor into controller; and portable stimulation paired with home-based amplitude training would test whether the model survives outside a tertiary rehabilitation department.

## 5. Conclusion

In this single-blind randomized controlled trial, adding 10 Hz rTMS over M1 and SMA to 8 weeks of LSVT BIG produced larger gains in motor symptoms, balance, mobility, and freezing of gait than LSVT BIG alone, with large between-group effect sizes at post-intervention that widened further at 3-month follow-up while control-group benefits attenuated. The clinical divergence was accompanied by a coherent physiological signature—higher M1 and SMA activation, stronger M1–SMA connectivity during walking, and reduced lower-limb co-contraction—consistent with, though not proof of, a central–peripheral closed-loop mechanism in which cortical priming stabilizes training-induced plasticity. The intervention was safe, with only mild transient stimulation-related events. These findings position combined rTMS–LSVT BIG as a promising strategy for refractory gait dysfunction in Hoehn–Yahr 2–3 PD, and they justify multi-center, sham-controlled, longer-term trials before the approach is adopted as standard practice.

## Declarations

### Author Contributions

Conceptualization, Jinxu Xu and Qi Liu; methodology, Jinxu Xu and Yongxue Li; software, Qi Liu; validation, Xianhe Shi, Chuanwei Xu and Zhixian Liu; formal analysis, Xiuxiu Li and Qi Liu; investigation, Xiuxiu Li, Jinxu Xu and Yongxue Li; resources, Jinxu Xu; data curation, Xiuxiu Li and Qi Liu; writing—original draft preparation, Xiuxiu Li; writing—review and editing, Qi Liu, Jinxu Xu and Zhixian Liu; visualization, Xianhe Shi; supervision, Qi Liu; project administration, Qi Liu. All authors have read and agreed to the published version of the manuscript.

### Institutional Review Board Statement

The study was conducted in accordance with the Declaration of Helsinki and approved by the Medical Ethics Committee of the Lianyungang Affiliated Hospital of Nanjing University of Chinese Medicine (protocol code 2023-Ethical Review(XJS)-28, 31 December 2023).

### Informed Consent Statement

Written informed consent was obtained from all subjects involved in the study.

### Data Availability Statement

The raw data supporting the conclusions of this article will be made available by the corresponding author upon reasonable request, without undue reservation.

## Data Availability

https://www.medicalresearch.org.cn/clinicalResearch/researchInfo?id=64b0443a-f80e-46a5-99e5-1a97e1ad2db0

https://www.chictr.org.cn/bin/userProject

## Acknowledgments

The authors thank the patients and their families for their participation and the rehabilitation team of the Lianyungang Affiliated Hospital of Nanjing University of Chinese Medicine for technical support.

## Trial registration

Chinese Clinical Trial Registry, ChiCTR2400087654.

## Ethics approval

Medical Ethics Committee of the Lianyungang Affiliated Hospital of Nanjing University of Chinese Medicine, approval no. 2023-Ethical Review(XJS)-28, dated 31 December 2023.

## Supplementary Materials

Table S1: CONSORT 2025 checklist completed with manuscript page numbers. Figure S1: full standardized CONSORT flow diagram. Figure S2: graphical abstract illustrating the “central modulation–peripheral execution” model and key findings. No other supplementary materials are provided.

## Abbreviations

PD: Parkinson’s disease
LSVT BIG: Lee Silverman Voice Treatment BIG
rTMS: repetitive transcranial magnetic stimulation
fNIRS: functional near-infrared spectroscopy
sEMG: surface electromyography
ITT: intention-to-treat
FOG: freezing of gait
M1: primary motor cortex
SMA: supplementary motor area
PFC: prefrontal cortex
HbO: oxygenated hemoglobin
HbR: deoxygenated hemoglobin
iEMG: integrated electromyography
ROM: range of motion
UPDRS-III: Unified Parkinson’s Disease Rating Scale Part III
BBS: Berg Balance Scale
TUG: Timed Up and Go
FOG-Q: Freezing of Gait Questionnaire
LED: levodopa equivalent daily dose
RMT: resting motor threshold
MEP: motor evoked potential

---

**Figure S1.**
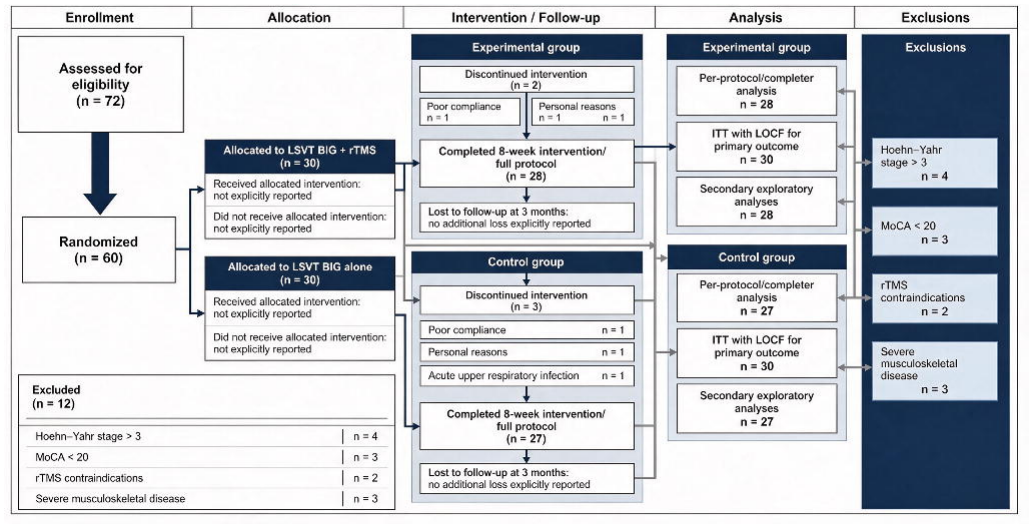
CONSORT Flow Diagram

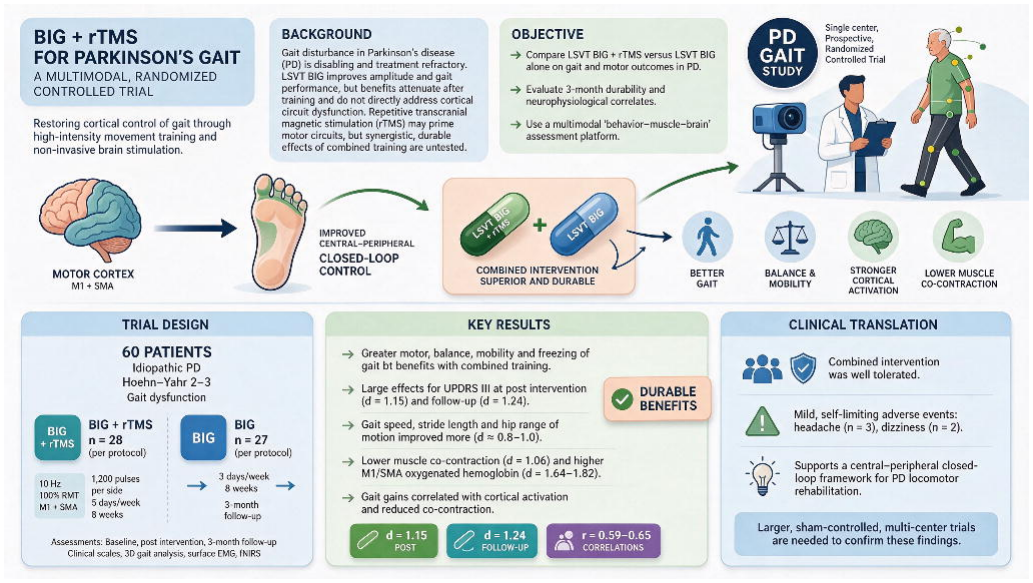

